# Walking barefoot: towards baseline acute injury statistics

**DOI:** 10.64898/2026.12.07.26369638

**Authors:** Zoltan Derzsi

## Abstract

Habitual footwear use is mainly justified for its protection from acute injuries. While there is an extensive discussion about the chronic musculoskeletal harms from shod walking, the acute injury likelihood from habitual barefoot walking in the built environment has not been quantified. This pilot study aimed to estimate the risks of barefoot walking in everyday activities and in a controlled scenario. Data were collected from six adults using citizen science methods using cloud storage and online forms: two habitually barefoot walkers (113 and 172 days), and over a 7-day conference, two other barefoot and two shod attendees. Injuries were self-scored with a study-specific severity scale. Cumulatively, the barefoot participants walked over 1 million steps with a single minor injury reported, after prolonged walking on a stony beach terrain, with no medical attention required. There were no injuries reported during the conference. For barefoot walkers in built environments, the reported injury corresponded with overexertion or unfamiliar terrain, rather than from hazards encountered while walking barefoot per se. The measured injury rate is less than one per million steps. Limitations include small sample size, self-reported exposure and outcome, non-standardised step counting, and selection of experienced barefooters. These preliminary findings provide feasibility evidence for a larger study to quantify the acute injury risks of walking barefoot in built environments.

## Introduction

The traditional argument for the use of footwear is commonly presented as a combination of three aspects: first, footwear protects from acute injuries, such as punctures or cuts from sharp objects, it also offers thermal protection by providing insulation from hot and cold surfaces and hazardous materials; second, it offers orthopaedic support to prevent strains on the foot’s structure; third, it provides a hygienic barrier from the outside environment, protecting from infections. Additionally, the use of footwear is exhibited as part of societal, sport and professional norms - not just as part of daily attire but also in situations where appearance is prioritised over function or comfort; in sports where comfort or performance improvement is required; and perhaps most importantly, for its hard surface that protects against sharp objects - excluding its role as occupational personal protective equipment (PPE), as this property alone will not make a hazardous surface safe to walk on.

In a previous literature review that focused on the sensory and biomechanical aspects of barefoot walking as an everyday activity (Derzsi, 2025), the second and third aspects of traditional argument were examined in detail. Evidence was presented that orthopaedic support is indeed required for people who grew up habitually shod, because the restrictive nature of non-tailor-made (Barnett, 1962), commercially available, poorly fitted, mass-produced footwear does not allow the natural musculoskeletal movements of the feet. Over the years, the absence of repeated mechanical exposure does not allow the strengthening of pedal structures - bones, ligaments, muscles, plantar lipid layers and skin resistance. This creates a vicious circle - footwear is indeed required for the feet because they are weak, but they are weak because the use of footwear has not allowed strengthening in the first place. This in turn gives rise to a number of adverse biomechanical changes (Franklin, Grey, Heneghan, Bowen, & Li, 2015) of habitually shod people. Even with the worst cases treated via surgical intervention, the adverse cumulative effects lower the quality of life especially in old age: foot deformities are reported to be present in the majority of elderly people(Chaiwanichsiri, Janchai, & Tantisiriwat, 2009), not only increasing the risk of falls and reduced mobilityMenz, Morris, and Lord (2006), but the resulting sedentary lifestyle carries its own additional health risks, including diabetes and cardiovascular disease(Rodríguez-Sanz et al., 2018). Managing the adverse biomechanical and musculoskeletal effects that the literature correlated with habitual footwear use is a difficult(Menz, 2008) and expensive process. Further, for the hygiene aspect, a typical outside environment that is cold and dry is much less favourable for microbiome growth (including, but not limited to, Tinea Pedis) than extensively worn, moist, warm and restrictive footwear (Sasagawa, 2019).

### Injuries from hot and cold and its link to cardiovascular health

Human feet are thermally managed by several mechanisms. Local muscle activity can generate heat(Reinstein, Weisman, & Masharawi, 2024), and separate vascular mechanisms are classified that exploit blood as a heat-transferring working fluid (i.e. as ‘coolant’)(Wang, Cheng, He, & Mu, 2022): the cold-induced vasodilation (CIVD)(Bazett, Mendelson, Love, & Libet, 1948; Dobnikar, Kounalakis, & Mekjavic, 2009) and for hot temperatures, in addition to perspiration, the cutaneous active vasodilation (CAVD) (Francisco & Minson, 2018). Walking barefoot involves increased plantar muscle activity (Reinstein et al., 2024) which in turn increases local blood flow and local heat generation. In hot environments, along with increased perspiration, this helps cooling the feet, but only when the plantar skin surface is given a chance to cool down: standing steadily on hot surfaces for a prolonged time risks low-temperature burns, whereas reducing contact time (i.e. walking on it) reduces the probability of suffering burns considerably. The same applies to cold environments, provided that the body’s core temperature is otherwise maintained: walking on cold surfaces poses less of a risk of developing frostbite than standing on it. However, it must be noted that while the thermal comfort range can be increased via training, the absolute thermal limits cannot(Daanen, Koedam, & Cheung, 2012; Reynolds, Mekjavic, & Cheung, 2007), and that these thermal limits vary greatly from person to person. Irrespective of the above, any impairment in cardiovascular health that reduces blood flow in the feet, such as complications from diabetes, can reduce the absolute thermal limits considerably.

One of the most important features that closed footwear can provide is supplementary thermal insulation. In hot environments, CAVD is capable of maintaining the shod foot’s temperature despite not being able to radiate heat to the environment, at the cost of the increased perspiration and providing a favourable environment for excessive microbiome growth. For cold environments, provided that the footwear in question provides adequate thermal insulation, CIVD ensures that the feet are kept at an acceptable temperature by increasing the flow of warm blood. However, due to the restrictive nature of closed footwear, walking shod elicits less muscle activity and in turn generates less heat when compared with barefoot walking(Reinstein et al., 2024). Paradoxically, especially when the footwear fails to provide adequate insulation (due to water leak, for example), a shod walker would be at higher risk of developing frostbite than a barefoot walker in the same environment.

### Acute injuries

While the orthopaedic and hygiene aspects were systematically challenged in the literature review referenced above, this is much less the case for the first aspect, the acute injury risk. Specific footwear models exist that are designed to give as much sensory feedback as possible to the wearer, which has been shown to reduce the risk of falls (Alfuth & Rosenbaum, 2012). The mass-produced, poorly fitted footwear commonly available and worn however, due to its design, reduces this sensory feedback; and this puts many habitually shod people at increased risk of being injured from losing balance and falling. A similar effect is observed in diabetics with peripheral neuropathy (Simoneau, Ulbrecht, Derr, & Cavanagh, 1995) and people suffering from disc herniation around the L5-S1 vertebrae (Frost, Bijman, Strzalkowski, Bent, & Brown, 2015), with both conditions leading to reduced plantar sensation.

A commonly associated function of closed footwear is the protection against cuts and abrasions: the added layers are assumed to reduce acute injury in shod walkers compared to barefooters, and this warrants the trade-off with the chronic, poorly-fitted footwear-related problems that are documented for over a century (Heifetz, 1937; Hoffmann, 1905).

The literature review referenced above found no direct evidence supporting this assumption (Derzsi, 2025). The closest study was a side-by-side comparison conducted in Japan in 1996, where they separated schoolchildren into barefoot and shod groups AOYAGI, UCHIYAMA, KOBAYASHI, SHIBAWAKA, and ETO (1999). While the full text is in Japanese, the abstract is in English. Based on the abstract alone, without relying on translation, barefoot schoolchildren were more safety and hygiene aware, and there was no mention of acute injuries. As the rest of the article was not translated to English, here, it is cited as a directional precedent and not a comparison control.

Apart from Aoyagi et al 1999, no studies were found that attempt to find a baseline of acute injury probability of habitual barefoot walkers, and compare it with the same measured with habitually shod people. Conducting such a study is indeed difficult, because as of 2026, the habitually barefoot population and the habitually shod population are completely different socio-economic groups that are also geographically separated. Perhaps notable exceptions are Australia, the Republic of South Africa, and New Zealand where habitual barefooters live in modern built environments together with shod people in greater numbers. This latter part is where the barefoot versus shod argument was voiced again in 2008 (Rome, Hancock, & Poratt, 2008), almost a decade after Aoyagi et al 1999. Almost another decade later, the difficulties of conducting a side-by-side comparison of biomechanics in children and adolescents arose, where the shod population was from Germany, and the barefoot population was from South Africa (Hollander, De Villiers, et al., 2017).

Therefore, in this pilot study, as an attempt to assess the feasibility and to perfect the methods before running the full study to address this research gap, the rate of acute injuries was measured in a cohort of habitual barefoot walkers that live closer - both socio-economically and geographically - to habitually shod people. This is primarily made possible due to a gradual shift in public attitude in the past years about preventative healthcare, that resulted in the expansion of popularity of movements and entities such as the ‘Society for Barefoot Living’. Despite the increased popularity, finding barefooters that co-habit with shod people in built environments is still difficult, because comparatively they are a very small minority. Using conventional methods (random sampling, call for participants, physical advertisements) in any locality alone is not possible to build up a participant pool. In this pilot study, due to the scarcity of participants, they were recruited from social media, and data was collected using citizen science methods. Although this might create bias, it is currently the only way to collect any data at all from this specific population.

## Methods

The long-term ‘Habitual barefoot walker’ participants were adults (age range: 18-65), anglophones who live in built environments but undertake the overwhelming majority of their daily activities barefoot, were recruited via specialised social media enthusiast groups (such as Discord, Reddit, Facebook). The data was collected using citizen science methods using online documents that were only accessible by the participant and the author: other information, including demographic/health data, usual physical activity and previous foot/ankle problems were not recorded. None of the participants received compensation in any way, nor did they have subsequent contact from the author until after the data collection ended: the instructions were given at the beginning and no other data or information was requested to reduce participant burden and to minimise dropout. The participants received an information sheet describing the author’s details and the purpose of the study that specifically highlighted its exploratory nature, including inclusion criteria. Prior to beginning, they gave online informed consent to the study. They were asked to upload the number of steps walked in a day during their everyday activities using their own equipment (i.e. pedometer, fitness tracker, smart watch, mobile phone - the exact makes and models of the devices were not disclosed, and therefore not standardised, and could not be independently verified.), and to indicate whether they had an injury in the online spreadsheet, in accordance with RECORD guidelines (Benchimol et al., 2015), the collected data is included with this paper as supplementary material.

On a voluntary basis, the participants were also asked to describe the severity and nature of any potentially occurring injuries using an adapted version of Baker et al 1974’s (Baker, o’Neill, Haddon Jr, & Long, 1974) injury severity scale. This was provided with the study information sheet, and is included with the supplementary material. The score was self-assigned by the participant, with a range of 0 to 5, with 0 corresponding to no injury, and 5 where medical attention is needed. While the injury severity rate is principally a clinical measure, here it is used as a standardised severity/burden scale, rather than a clinical diagnosis: the conversion included the merging of complaints from illness too - for instance, to reflect the fact that a plantar skin area already exhibiting the symptoms of fungal infection may be more easily broken than the healthy parts. Further, for the sake of simplicity, the description of the injury is expected to be brief, and is not supposed to contain all the clinical details as it is the protocol in the modern-day equivalent (Injury et al., 2020) of Baker’s severity scale.

In addition to the habitual barefoot walker group, data was collected in a different scenario, throughout a 7-day-long scientific conference. In the ‘Conference attendees’ group, there were both shod and barefoot people, with the same task - the key differences are that attending the scientific conference is not an everyday activity, and all the participants walked in the same venue, but not necessarily walking along the same paths or exposed to the same hazards. The participant recruitment and data collection methods were slightly different: in addition to the conference’s social media platform, a single recruitment flyer about the study (highlighting that it was in fact *not* a job advert) was attached to the jobs board with the author’s contact details. The collected data was sent to the author via private and anonymous messages after the conference ended, in different formats the participants themselves saw fit for the purpose.

The participants from both barefoot groups recruited for this study are self-reported experienced walkers living in built environments, and confirmed that they are undertaking ‘the overwhelming majority’ of their daily activities unshod. They have been briefed about the purpose and the exploratory nature of the study, the self-reporting protocol and injury description, and in both the recruitment posts and the participant information sheet, they were explicitly asked not to change their daily habits ‘just to prove a point’. The ‘Conference attendees’ retained a shod observational group for a within-scenario comparison. Due to the pilot nature of the study with limited sample size, the analysis is descriptive only.

### Risk of bias

As participants were recruited from social media groups and received no compensation, the sampling may favour individuals who are highly motivated, which may limit the generalisability to the broader population. Out of the 7 participants signing up for the study in the ‘Habitual barefoot walkers’ group, 4 did not provide any data at all, which may display attrition bias - by dropping out from lack of interest. One participant only provided 10 days’ worth of data, but due to the weather conditions where they lived, could not confirm which days they were barefoot or wore minimalist shoes, therefore this data was not included in this study. Due to the citizen science methods employed, the self-reported data is not independently verified, and may introduce reporting or recall bias. None of the barefooters were beginners, and this may bias the injury rates downwards. Missing data was not imputed, and only the days were counted as ‘sampled days’ when step count was recorded.

## Results

For the ‘Habitual barefoot walkers’ group, data from two participants were collected, and a summary is shown in Table 1. Similarly, for the ‘Conference attendees’, data from two different experienced barefooters, along with data from two shod participants was obtained, and a summary of it is shown in Table 2.

**Table 1:** Summary of the collected data from 2 habitually barefoot walkers.

| **Participant Code** | **Number of days logged** | **Min** | **Median** | **Max** |
|---|---|---|---|---|
| FH22CK | 172 | 194 | 2539 | 13155 |
| PF72LL | 113 | 205 | 3761 | 24131 |

**Table 2:** Summary of the collected data from the 4 conference attendees.

| **Participant** | **Min** | **Median** | **Max** |
|---|---|---|---|
| Shod - WF | 11951 | 16352 | 28323 |
| Shod - NA | 11119 | 13632 | 15514 |
| Barefoot - MN | 8695 | 15139 | 19875 |
| Barefoot - HS | 4834 | 15498 | 19371 |

From the two participants in the ‘Habitual barefoot walkers group’, the first participant, over the period of 172 consecutive days, walked a total of 537894 steps. The daily minimum was 194 steps, the daily maximum was 13155 steps, with the median being 2539 steps. The second participant, over a period of 170 days, data for 113 days were submitted: there were 10 gaps in the data, ranging from 1 to 13 days, otherwise the submitted data is continuous. The second participant walked a total of 526197 steps. The daily minimum was 205 steps, the daily maximum was 24131 steps, with the daily median being 3761 steps. The two participants walked a total of 1064091 steps, over 285 sampled days. During this period, one injury was reported. On a scale of 0 to 5, it was rated as a 2, and the participant described it as: ‘Pain in the left foot, area of metatarsal bones, upper side (…) started the next day after walking on a stony beach (…) for a prolonged time’.

In the ‘Conference attendees’ group, over the span of 7 consecutive days, reported no injuries, the two shod participants walked 213348 steps in total. The first shod participant walked a total of 120963 steps: the daily minimum was 11951, the daily maximum was 28323, with the daily median being 16352 steps; the second shod participant walked a total of 92385 steps: the daily minimum was 11119 steps, the daily maximum was 15514 steps, with the daily median being 13632 steps. The barefoot participants walked a total of 201711 steps. The first barefoot participant walked a total of 104773 steps: the daily minimum was 8695, the daily maximum was 19875, with the daily median being 15139 steps; the second barefoot participant walked a total of 96938 steps: the daily minimum was 4834, the daily maximum was 19371, with the daily median of 15498 steps. There were no injuries reported. One shod participant reported ‘bilateral stiffness and pain’ in the calves and knees from walking and standing for a prolonged time, but did not classify it as a footwear-related acute injury, but rather as a consequence of increased physical activity.

## Discussion

Out of the 7 habitual barefoot walker participants that signed up for the study, five were excluded. The observed baseline injury rate measured for the two habitual barefoot walkers that completed the data collection, was 0.93 per million steps walked. No injury required medical attention. No injuries were reported among the two shod and the two unshod conference attendees. The participant pool was chosen to be different from previous studies, where more often than not, the habitually barefoot group is chosen from people living in rural areas in developing countries. Here, through the use of English-speaking social media, the recruited participants live in built environments, and self-reported having the necessary muscle mass and fat pads developed to protect them from the initial acute injuries. This group grew up shod, and chose to transition to become habitually barefoot in adulthood at some point in the past. The ‘Conference attendees’ group of shod and barefoot participants while having attended the same conference, is not guaranteed to have walked along the same paths, and is not guaranteed to have walked on exactly the same surfaces or encountered the same hazards. For this reason, and because biomedical and socio-economic data was not collected, direct comparisons are not possible. However, the two groups can serve as ‘observational comparison’ to each other. The average median daily step count for the two habitual barefoot walkers is 3150, and one injury was reported over the 285 data collection days. Over the seven-day period, the barefoot conference attendees’ average median daily steps were considerably larger, 15318.5, which is comparable to the shod attendees’ 14992 steps. There were no acute injuries reported, apart from one shod attendee’s muscle discomfort that the participant did not classify as footwear-related injury. Broadly, this is consistent with Aoyagi et al 1999, who found that barefoot education was associated with more prominent safety- and hygiene aware behaviour in schoolchildren (AOYAGI et al., 1999). Although that is a behavioural finding, and differs in age, setting, and participant numbers, it is cited here for directional context and not as a controlled comparison. The description of the injury by the habitually barefoot walker participant was similar to what the shod conference attendee reported: muscle discomfort as a result of transiently increased physical activity. From the descriptions submitted, the habitual barefoot walker encountered a rougher, stonier terrain than they normally walked on, which in turn required increased plantar muscle activity. This is analogous to the shod conference attendee’s report, whose usual daily physical activity is probably less than what was required at the conference. Yet, the barefoot participant did classify it as an acute injury, whereas the conference attendee did not – this duality may be due to individual differences in pain threshold. The conference attendee recruitment flyer used ‘abrasions’ and ‘blisters’ as examples for foot-related acute injuries. Due to the varied nature of everyday activities where the required physical activity may greatly vary, in terms of plantar muscle utilisation, attending a scientific conference here is assumed to be indeed different than other everyday activities - of walking in a park or going to the supermarket. Therefore, pooling the number of steps walked together is not a reasonable step here, and these figures are treated separately. In total, from the barefoot walker participants, 1064091 steps were walked during data collection, and one injury was reported, yielding an observed injury rate of 0.000000939 per step, or 0.0939 injuries per 100000 steps. The same applies to the shod attendees - even if no injuries were reported, if nothing else, it just shows that the injury probability cannot reliably be extracted from this small amount of pilot data that was collected. This pilot study’s findings highlight how cognitive biases influence the perception of what risks are acceptable and what aren’t: the observed acute injury rate, despite the study’s many shortcomings, is orders of magnitude lower than what an uninformed member of the public would expect.

Therefore, considering all the evidence presented in the literature across a century of studies that correlates the chronic harm suffered with poorly fitted, mass-produced footwear (Barnett, 1962; Buldt & Menz, 2018; Echarri & Forriol, 2003; Hoffmann, 1905; Ib, 1965; Rao & Joseph, 1992; Shulman, 1949), especially when habitually wearing them in situations when the thermal and mechanical protection is not required, in light of the magnitude of this pilot study’s injury rate, would warrant a re-evaluation of the risk-benefit trade-off(Agussalim & Ingkaninan, 2025; Conti & Silverman, 2002; Hollander, Heidt, Van der Zwaard, Braumann, & Zech, 2017; Knapik, Trone, Tchandja, & Jones, 2014; Reinstein et al., 2024; Zech, 2023) regarding chronic musculoskeletal health (Hollander, Petersen, Zech, & Hamacher, 2022; Kinz, Groll-Knapp, & Kundi, 2021; Nilsonne, 1930; Rodríguez-Sanz et al., 2018; Yu, Fan, Fan, et al., 2020), and its long-term effect on public health(Cavlak, Ata, & Algun, 2025; Gougoulias, Lampridis, & Sakellariou, 2019; Heifetz, 1937; Kim, Lee, Kim, & Shin, 2024; Menz et al., 2006; Umar, Idrees, Umar, Khalil, & Rizvi, 2022). On ‘mechanical protection’ specifically, the evidence is mixed: occupational injury data suggests that protective footwear changes the nature of injury, rather than reducing them (Conti & Silverman, 2002), and military studies that used running shoes instead of combat boots for basic training reported no significant difference in injury rate (Knapik et al., 2009, 2014). These studies did not measure the acute injury rate of habitual barefoot walking in built environments, and this is the gap that this pilot attempts to address.

It is important to note that the participant pool in either group was not beginner barefooters. This being a pilot study, the number of participants was low, and the data collection methods were modified to maximise compliance. Baseline data (demographics, health, foot-related history) will be collected for the full study. As of 2026, barefooters in built environments are difficult to find, and even more difficult to recruit for longitudinal studies. All of the five participants had the training to build up the necessary muscle volume and plantar lipid layers, which is essential for both endurance and safety. In the information sheet, participants were explicitly asked not to change daily habits for the purpose of the study. The data presented here are self-reported from unpaid and uncompensated volunteers. The study’s open nature about its motivation to quantify barefoot safety has likely selected highly committed barefooters, which may drive the measured injury probability downward. The acute injury risk for beginners, while not measured in this study, can be safely assumed to be higher, at least initially during the first few weeks of transitioning: this is similar to what is in the barefoot running literature. The transitioner is most likely to suffer soft-tissue crush injuries (Mei et al., 2020; Oddy, 2025) and in extreme cases, metatarsal bone fractures (Arndt, Ekenman, Westblad, & Lundberg, 2002). However, barefoot walking may actually improve the recovery time from such injuries (Rowlands & Plumb, 2019), not least due to - with respect to being shod - the increased blood perfusion from both higher muscle activity and lack of externally applied constriction, and the decreased microbiome growth. Based on these findings, in addition to repeating this study with a much larger active participant cohort, further studies should explore three main directions: (1) characterising the transient acute injuries occurring over time when habitual shod walkers transition into habitual barefoot walking; (2) investigating the cardio-vascular aspect of barefoot walking, especially in relation with chronic diseases such as hypertension or diabetes; (3) longitudinal studies to assess the likelihood of developing chronic pedal musculoskeletal problems of habitual barefooters living in built environments that grew up habitually shod.

## Conclusion

This pilot study measured that the rate of developing acute injuries for habitual barefoot walkers that live in built environments. The measured rate is less than one per million steps. These findings are preliminary and limited by the small sample size, self-reported data, non-standardised counting and selection of experienced barefooters, these descriptive observations provide the rationale for a full study to more accurately quantify the acute injury risks of barefoot walking in built environments.

## Supporting information

Raw data the two tables are bases upon

## Data Availability

All data collected is included as supplementary material

## Ethical and funding statement, declarations

The study was approved (HRPP-2026-76) by New York University Abu Dhabi’s Institutional Review Board. Informed consent was obtained online prior to data sharing.

No funding was received or awarded for this study.

For the purpose of improving readability, text cohesion and where applicable, translation from Japanese to English, verification, the author used his own local AI pipeline (including, but not limited to, using large language models, such as gemma4:31b (Team, 2026), muse-glimmer:30b, qwen3.8:27b (Qwen Team, 2026)). No artificially generated text was pasted into this article. All AI-based suggestions were paraphrased by the author.

## Acknowledgements

The author would like to thank the participants of this pilot study. They provided the data without any incentive or reward, and with scientific-level rigour over an extended period of time. Additionally, the author would like to thank Mel Knott, for her input while writing.

